# Targeting Social Reward Sensitivity to Improve Social Disconnection in Anxiety and Depression: A Randomized Controlled Trial of Amplification of Positivity versus Stress Management Training

**DOI:** 10.64898/2026.12.26.26371384

**Authors:** Isabella G. Spaulding, Madeleine Rassaby, Samantha N. Adams, Jessica A. Bomyea, Feng He, William J. Sieber, Holly B. Shakya, Sonia Jain, Murray B. Stein, Charles T. Taylor

**Author notes:** Corresponding author: Charles T. Taylor, Ph.D., 9500 Gilman Drive (Mail code 0855) La Jolla, CA, 92093-0855, USA, Trial registration: https://clinicaltrials.gov/study/NCT04945239.

## Abstract

**Objective:** The positive valence system supports social connection yet is hyporesponsive in internalizing psychopathology and insufficiently targeted by prevailing therapies. Amplification of Positivity (AMP) is a transdiagnostic cognitive-behavioral intervention shown to enhance social reward sensitivity, a candidate mechanism underpinning social connection. This randomized controlled trial tested replication of AMP-related social reward target engagement relative to Stress Management Training (SMT) and examined whether increases in social reward sensitivity correlated with social connection improvements.

**Method:** N=109 adults with clinically elevated anxiety or depression and social impairment were randomized to 6 sessions of AMP (n=55) or SMT (n=54). Changes in social reward sensitivity were assessed via 1) functional magnetic resonance imaging of striatal activation to social reward and 2) approach behaviors and positive affect during a standardized social affiliation task. Changes in social connection were measured using global self-report surveys, ecological momentary assessment, and following the affiliation task.

**Results:** Striatal activation during social reward anticipation did not change following AMP but decreased following SMT. AMP produced greater increases in approach behavior (d=0.62 [95% CI=0.18–1.06]) and positive affect (d=0.38 [95% CI=-0.05–0.82]) during social affiliation compared to SMT. Across both treatments, increases in positive affect and approach behavior correlated with social connection improvements, though associations varied in magnitude across outcomes. Medium-to-large social connection improvements were observed across treatments; AMP showed the largest gains relative to SMT in social satisfaction (d=0.32-0.43).

**Conclusions:** Targeting positive valence processes may help individuals with anxiety or depression respond to social reward opportunities that support social connection and quality.

**Public Health Significance:** This randomized controlled trial provides evidence that Amplification of Positivity (AMP), relative to an active control condition, improves how people experiencing anxiety or depression respond to social reward opportunities. Improvements in these processes were associated with improvements in social connection over treatment. These findings support continued examination of social reward and AMP for improving social connection in internalizing disorders.

---

The positive valence system (PVS) is increasingly recognized as an important yet historically underemphasized treatment target for internalizing disorders that is not sufficiently engaged by prevailing therapies (Craske et al., 2024; Dunn et al., 2020; Hoffman et al., 2024). One critical role served by the PVS involves the formation and maintenance of healthy social connections (Delgado et al., 2023; Ramsey & Gentzler, 2015). A growing literature within internalizing disorder samples reveals robust associations between the PVS and social connection, beyond negative valence processes (Gross et al., 2025; Taylor, Pearlstein, et al., 2017; Taylor, Pearlstein, & Stein, 2020) that serve as the central targets for existing evidence-based therapies. The relatively modest improvements observed for social connection outcomes following first-line therapies (e.g., Hofmann et al., 2014) may be explained in part by insufficient engagement of PVS processes that underpin social connection. The current study evaluated the effects of a PVS-targeted cognitive-behavioral intervention intended to enhance social connections in internalizing disorders through increasing engagement with and responsiveness to social reward.

Social connection is a multifaceted construct comprised of multiple, and at times distinct, features of one’s social functioning, including *structure* (the size and variability of relationships within one’s social network and the frequency of social contact); *function* (the needs and goals social connections serve (e.g., perceived support) and distress associated with perceived lack of connections (i.e., loneliness)); and *quality* (positive and negative aspects of our social relationships (e.g., perceived satisfaction, closeness, or conflict); Holt-Lunstad, 2024).

Individuals with internalizing psychopathology, including anxiety, depressive, and trauma-related disorders, experience social disconnection across all three domains, including greater social isolation, loneliness and perceived lack of support, and dissatisfaction with social relationships or roles (Cacioppo & Cacioppo, 2018; McKnight & Kashdan, 2009; Saris et al., 2017). First-line psychological treatments produce modest improvements in social functioning that are much smaller than improvements observed for diagnosis-specific symptoms (Hofmann et al., 2014; McKnight & Kashdan, 2009; Renner et al., 2014). For example, a meta-analysis of cognitive behavioral therapy (CBT) for anxiety disorders found small within-CBT improvements in satisfaction with social relationships (i.e., social quality of life; Hedges’ g=0.25) alongside large reductions in anxiety symptoms (Hedges’ g=0.95; Hofmann et al., 2014). Even after clinically meaningful symptom change (McKnight & Kashdan, 2009) or remission (Saris et al., 2017), impairments in social connection domains persist. Thus, findings suggest current interventions do not fully engage the mechanisms that foster positive social connections.

Current knowledge points to multiple candidate mechanisms underpinning the formation and maintenance of social connections (Delgado et al., 2023). Because social opportunities include the potential for both reward and punishment (e.g., developing a meaningful connection or being rejected), incentive processing systems that regulate sensitivity to positive versus negative valence outcomes play a central role in social connection (Gable & Berkman, 2008).

Affiliative, positive valence cues from others (e.g., smiling, social initiation) trigger approach motivation and the anticipation of rewarding social outcomes (Tamir & Hughes, 2018). This motivation promotes social approach behaviors, including active engagement, responsiveness, and self-disclosure, which send positive interpersonal messages (e.g., interest, understanding, caring) that invite complementary responses from others, thereby further increasing exposure to social rewards. The experience of positive affect in response to social rewards motivates individuals to seek future opportunities to connect with others (Taylor, Pearlstein, et al., 2017; Vittengl & Holt, 2000). Together, these processes generate a reciprocal cycle supporting the initiation and strengthening of social connections (Alden & Taylor, 2004; Ramsey & Gentzler, 2015; Taylor, Rassaby, & Spaulding, 2026). Positive affect and approach behaviors are central throughout this cycle because they drive people to pursue social connections, increase the likelihood of eliciting positive responses from others, and motivate future actions directed toward social engagement and connection.

The mesolimbic reward circuit underlies this process of forming and maintaining social connections (Fareri & Delgado, 2014; Martins et al., 2021), with the striatum playing an integral role. The striatum reliably engages during anticipatory social reward processing (Martins et al., 2021), even to decontextualized, minimalistic social cues (e.g., smiling faces; Tamir & Hughes, 2018), similar to other primary and secondary reinforcers. Thus, striatal activation during anticipation of social reward, reflecting social reward sensitivity, is thought to serve as a building block for supporting social connection (Tamir & Hughes, 2018). Internalizing disorders, most notably depression (Whitton & Pizzagalli, 2022) and some forms of anxiety (Kashdan, 2007; Nawijn et al., 2015; Taylor et al., 2022), are characterized by diminished positive valence sensitivity as indexed by low positive affect (Kashdan, 2007) and reduced approach motivation and behavior (Richey et al., 2019; Trew, 2011). Alterations in reward neurocircuitry in individuals with depression and anxiety are also well-established (Keren et al., 2018; Nawijn et al., 2015), including blunted striatal activation during the anticipation of social rewards (Richey et al., 2017; Cremers et al., 2015). Social anhedonia, or the loss of interest in and pleasure from social experiences, is also common in internalizing disorders and is associated with greater social impairments (Barkus & Badcock, 2019; Olson et al., 2021). Although heightened negative valence system activation is a defining feature of internalizing disorders (characterized by hypervigilance for threat, negative affect, and avoidance), positive valence processes are associated with social connectedness beyond negative valence processes including when measured as traits or states, and across laboratory (e.g., dyadic affiliation) and naturalistic contexts (e.g., ecological momentary assessment; Gross et al., 2025; Taylor, Pearlstein, et al., 2017; Taylor, Pearlstein, & Stein, 2020).

First-line psychological treatments for internalizing disorders produce smaller improvements in positive valence relative to negative valence outcomes (Dunn et al., 2020; Hoffman et al., 2024), with patients on average remaining below normative levels following treatment (e.g., positive affect, anhedonia; Alsayednasser et al., 2022; Dunn et al., 2020). Several emerging psychotherapies were developed to explicitly target positive valence processes in internalizing disorders (Cernasov et al., 2024; Dunn et al., 2023; LaFreniere & Newman, 2023; Meuret et al., 2026; Solomonov et al., 2025). The current study evaluated Amplification of Positivity (AMP) – a cognitive-behavioral intervention developed to engage the positive valence system in the service of enhancing social connection (Taylor et al., 2024). AMP was designed based on the Positive Activity Intervention literature (Layous et al., 2014; Seligman et al., 2005) demonstrating the efficacy of strategies targeting positive valence thoughts, behaviors, and emotions through repeated practices, including noticing and amplifying responsivity to positive events (e.g., savoring, reminiscing, sharing positive experiences with others), promoting the experience and expression of gratitude, and engaging in kind or generous acts toward others.

Each of these strategies has strong empirical support for their role in upregulating biobehavioral systems involved in reward processing and social connection (Moll et al., 2006; Speer et al., 2014; Wagner et al., 2015; Williams & Bartlett, 2015) and are not routinely included in extant evidence-based therapies for internalizing disorders.

An initial waitlist controlled trial in adults with clinically impairing anxiety or depression found that 10 sessions of AMP led to large increases in positive affect (Taylor, Lyubomirsky, et al., 2017) and social connectedness (Taylor, Pearlstein, Kakaria, et al., 2020), with session-by-session increases in positive affect accounting for subsequent improvements in social connectedness, beyond reductions in negative affect (Taylor, Pearlstein, Kakaria, et al., 2020). A subsequent trial grounded within the National Institute of Mental Health (NIMH) experimental therapeutics framework (Insel, 2015) revealed that AMP increased social reward sensitivity (the treatment target) compared to waitlist – evidenced by greater pre- to post-treatment engagement of the striatum during social reward anticipation as well as increases in social approach behavior and positive affect during a standardized social affiliation task (Taylor et al., 2024). A dose comparison revealed that targeting the core domains (i.e., noticing and amplifying positive experiences, gratitude, kind acts) through 5 treatment sessions followed by 5 weeks of practicing skills was superior to a 10-session protocol with additional activities targeting the core domains.

## Current Study

The current study builds on this prior experimental therapeutics work to address two central aims. First, to test replication of AMP engagement of social reward sensitivity, the treatment target. Second, to establish that engaging social reward sensitivity is associated with improvements in social connection. To address these aims we conducted a two-arm, parallel randomized controlled trial (RCT) in adults endorsing clinically elevated anxiety or depression and social impairment – comparing AMP to Stress Management Training (SMT), a cognitive-behavioral protocol targeting the regulation of stress through relaxation, organization, and planning (e.g., time management, overcoming procrastination). AMP was hypothesized to be superior to SMT in increasing sensitivity to social rewards (Aim 1), including striatal activation during social reward anticipation (primary measure of target engagement) and positive affect and social approach behavior during a standardized social affiliation task (secondary target engagement outcomes). Treatment-related increases in social reward sensitivity were hypothesized to be associated with improvements in social connection (Aim 2). Social connection was measured using gold-standard global surveys of loneliness and perceived friendships (NIH Toolbox; primary outcome), participant- and confederate-reported desire for future connection following the social affiliation task (secondary outcomes), and exploratory measures including global surveys of satisfaction with social roles and activities and perceived support, as well as ecological momentary assessment (EMA) of perceived connectedness and loneliness. Finally, although this mechanism-focused experimental therapeutics trial was not intended nor powered to test clinical efficacy, we present exploratory analyses and effect size statistics on social connection outcomes to inform future trials.

## Methods and Materials

### Participants

Participants were 109 adults with clinically significant anxiety or depression and social impairment enrolled and randomized from March 2021 to December 2023. Participants were recruited via primary care clinics and community and online advertisements. Inclusion criteria included: 1) ages 18-55 (inclusive); 2) Overall Anxiety Severity and Impairment Scale (OASIS; Norman et al., 2006) ≥ 8 or Patient Health Questionnaire (PHQ-9; Kroenke et al., 2001) ≥ 10; 3) evidence of social disconnection on the Social Connectedness Scale Revised (SCSR; Lee et al., 2001) < 90; and 4) moderate or greater social impairment on the Sheehan Disability Scale-social domain ≥ 5 (Sheehan et al., 1996). See Supplemental Methods for exclusion criteria. Diagnostic interviews using the Mini International Neuropsychiatric Interview for DSM-5 (MINI Version 7.0.2; Sheehan et al., 1998) were conducted to determine eligibility. See Table 1 for demographic and baseline clinical characteristics.

**Table 1.** Patient Demographic and Baseline Clinical Characteristics.

| **Variable** | **Total (*N*=109)** | **AMP (*n*=55)** | **SMT (*n*=54)** |
|---|---|---|---|
| Gender identity: n (%) |  |  |  |
| Male | 38 (34.9%) | 18 (32.7%) | 20 (37.0%) |
| Female | 69 (63.3%) | 37 (67.3%) | 32 (59.3%) |
| Other | 2 (1.8%) | 0 (0.0%) | 2 (3.7%) |
| Age: Mean (SD), years | 29.2 (9.9) | 30.2 (10.8) | 28.2 (8.8) |
| Education: n (%) |  |  |  |
| Middle school graduate | 1 (0.9%) | 1 (1.9%) | 0 (0.0%) |
| High school, no diploma | 1 (0.9%) | 1 (1.9%) | 0 (0.0%) |
| High school graduate | 12 (11.3%) | 6 (11.3%) | 6 (11.3%) |
| Some college, no degree | 21 (19.8%) | 8 (15.1%) | 13 (24.5%) |
| Associate degree | 13 (11.9%) | 6 (10.9%) | 7 (13.0%) |
| Bachelor’s degree | 43 (40.6%) | 22 (41.5%) | 21 (39.6%) |
| Master’s degree | 8 (7.5%) | 5 (9.4%) | 3 (5.7%) |
| Professional or doctoral degree | 7 (6.4%) | 4 (7.3%) | 3 (5.7%) |
| Race: n (%) |  |  |  |
| White | 49 (45.0%) | 24 (43.6%) | 25 (46.3%) |
| Asian | 29 (26.6%) | 15 (27.3%) | 14 (25.9%) |
| Black | 4 (3.7%) | 1 (1.8%) | 3 (5.6%) |
| American Indian/Alaska Native | 2 (1.8%) | 0 (0.0%) | 2 (3.7%) |
| Middle Eastern/North African | 3 (2.8%) | 2 (3.6%) | 1 (1.9%) |
| More than one race | 13 (11.9%) | 7 (12.7%) | 6 (11.1%) |
| Unknown/declined to respond | 9 (8.3%) | 6 (10.9%) | 3 (5.6%) |
| Hispanic Ethnicity: n (%) | 30 (27.5%) | 16 (29.1%) | 14 (25.9%) |
| Relationship: n (%) |  |  |  |
| Single | 54 (49.5%) | 25 (45.5%) | 29 (53.7%) |
| Married | 21 (19.3%) | 12 (21.8%) | 9 (16.7%) |
| Member of unmarried couple | 28 (25.7%) | 15 (27.3%) | 13 (24.1%) |
| Divorced or separated | 4 (3.7%) | 2 (3.6%) | 2 (3.7%) |
| Widowed | 1 (0.9%) | 1 (1.8%) | 0 (0.0%) |
| Other | 1 (0.9%) | 0 (0.0%) | 1 (1.9%) |
| Employment: n (%) |  |  |  |
| Working now | 53 (48.6%) | 30 (54.5%) | 23 (42.6%) |
| Temporarily laid off/on leave | 2 (1.8%) | 0 (0.0%) | 2 (3.7%) |
| Looking for work/unemployed | 17 (15.6%) | 9 (16.4%) | 8 (14.8%) |
| Disabled | 1 (0.9%) | 1 (1.8%) | 0 (0.0%) |
| Keeping house | 1 (0.9%) | 0 (0.0%) | 1 (1.9%) |
| Student | 32 (29.4%) | 14 (25.5%) | 18 (33.3%) |
| Other | 3 (2.8%) | 1 (1.8%) | 2 (3.7%) |
| Diagnoses (%)* |  |  |  |
| Major Depressive Disorder | 65 (60.0%) | 35 (63.6%) | 30 (56.6%) |
| Social Anxiety Disorder | 69 (63.3%) | 33 (60.0%) | 36 (66.7%) |
| Generalized Anxiety Disorder | 77 (70.6%) | 39 (70.9%) | 38 (70.4%) |
| Posttraumatic Stress Disorder | 9 (8.3%) | 6 (10.9%) | 3 (5.7%) |
| Panic Disorder | 19 (17.4%) | 8 (14.6%) | 11 (20.4%) |
| Agoraphobia | 11 (10.1%) | 5 (9.1%) | 6 (11.1%) |
| Obsessive Compulsive Disorder | 11 (10.1%) | 5 (9.1%) | 6 (11.1%) |
| Eating Disorder | 6 (5.5%) | 4 (7.3%) | 2 (3.7%) |
| Mild Alcohol Use Disorder | 7 (6.4%) | 3 (5.5%) | 4 (7.4%) |
| Mild Cannabis Use Disorder | 10 (9.2%) | 4 (7.3%) | 6 (11.1%) |
| PHQ-9 (Mean (SD)) | 13.6 (5.0) | 13.7 (5.1) | 13.6 (4.8) |
| OASIS (Mean (SD)) | 11.4 (2.5) | 11.5 (2.6) | 11.4 (2.4) |
| SCSR (Mean (SD)) | 60.0 (13.8) | 59.2 (15.1) | 60.7 (12.5) |
| SDS (Mean (SD)) | 18.4 (5.3) | 19.1 (5.4) | 17.7 (5.2) |

*Note*. PHQ-9 = Patient Health Questionnaire. OASIS = Overall Anxiety Severity and Impairment Scale. SCSR = Social Connectedness Scale Revised. SDS = Sheehan Disability Scale.
\* Percentages sum to > 100% given high comorbidity across the sample.

### Treatment

Treatment consisted of 6 clinician-administered, individual sessions of one of two manualized treatments (AMP or SMT). The first 4 sessions were delivered weekly and the last 2 sessions were delivered biweekly to allow for additional skills practice. Treatments were delivered by master’s or doctoral level therapists or trainees in clinical psychology via telehealth (HIPAA compliant Zoom) to support social distancing during COVID-19. Sessions were audio-recorded and later rated for treatment adherence. See Supplemental Methods for treatment adherence scale descriptions.

### Amplification of Positivity (AMP)

AMP was designed to enhance positive valence experiences through three core elements: (1) increasing exposure and responsiveness to positive events; (2) practicing gratitude; and (3) engaging in prosocial acts of kindness towards others.

See Supplemental Table 1 for description of treatment modules by session.

### Stress Management Training (SMT)

Stress Management Training was designed to decrease stress responses via skills training. It was based on components of a manualized protocol evaluated in prior work (Whittal et al., 2010). Sessions consisted of psychoeducation on how stress interacts with anxiety and depression, identifying stress triggers, and progressive muscle relaxation training and organization skills to downregulate responses to stressors. See Supplemental Table 1 for description of treatment modules by session.

### Outcome Measures

#### Primary Target Engagement Outcome – Social Incentive Delay (SID) Task

The SID task (Spreckelmeyer et al., 2009) is designed to elicit neural responses during the anticipation and receipt of social reward^1^. The SID reliability activates reward processing regions in the brain, including the striatum (Martins et al., 2021). In the task, participants can gain social reward through on-time response to a target symbol preceded by a cue indicating the level of potential reward (i.e., no, low, or high). During reward receipt, participants viewed facial expressions of smiling faces with varying intensity of expression reflecting the level of reward. Consistent with the prior trial (Taylor et al., 2024), the primary outcome was change in striatal activation during social reward anticipation trials compared to implicit baseline. See Supplemental Methods for full description and visual depiction of the task.

#### Secondary Target Engagement Outcomes – Social Affiliation Task

Participants completed a standardized 18-minute conversation with a same-sex, trained experimental assistant (i.e., confederate) via HIPAA compliant Zoom. The participant and confederate alternated responding to questions gradually increasing in level of self-disclosure and emotional content.

Different questions and confederates were used at baseline versus post-assessment to reduce practice/familiarity effects. See Supplemental Methods for full description. This task reliably evokes positive emotions and approach behaviors that underpin perceived connectedness (Hoffman et al., 2021). Informed by findings from the prior trial (Taylor et al., 2024), we collected two measures of social reward sensitivity during the task: participant-reported positive affect after the task using the Positive and Negative Affect Schedule (PANAS) State version (Watson et al., 1988) and confederate-rated social approach behavior (Hoffman et al., 2021;

Taylor & Alden, 2011)^2^. Social approach behavior (e.g., self-disclosure, responsiveness) was rated using a 5-item scale reflecting affiliative behaviors important in facilitating connection during first encounters and was completed by the confederate immediately following the task.

#### Primary Clinical Outcome – Social Connection

Social connection was assessed across three measurement contexts: participant-reported global surveys (NIH Toolbox and PROMIS scales), ecological momentary assessment (EMA), and following the standardized social affiliation task. The primary clinical outcome assessment was a composite score of the NIH Toolbox Friendship and Loneliness surveys, measuring perceived availability of friends and companions and the perception that one is alone or socially isolated from others, respectively (Cyranowski et al., 2013). A composite score was chosen as together these measures comprise the NIH Toolbox Companionship measures and are strongly related (*r*=-0.67 in the current sample) constructs. The Loneliness survey was reverse scored and then both measures were standardized to z-scores and combined to create a composite score.

### Secondary and Exploratory Social Connectedness Outcomes

Secondary connection outcomes included the desire for future interaction scale completed by participants and confederates (Coyne, 1976; Pearlstein et al., 2019; Taylor, Pearlstein, & Stein, 2017), collected immediately following the social affiliation task. Exploratory social connection outcomes included NIH Toolbox Emotional Support (Cyranowski et al., 2013), PROMIS social satisfaction scales (Satisfaction with Social Roles and Activities, Satisfaction with Participation in Discretionary Social Activities; Hahn et al., 2010), and current moment social connectedness and loneliness averaged across 4 timepoints collected daily for 5 days of EMA (Gross et al., 2025). See Supplemental Methods for further scale descriptions.

### Non-Specific Treatment Measures

See Supplemental Methods for treatment credibility/expectancy, working alliance, and homework completion measures.

### Procedure

All participants provided written informed consent before beginning participation in the study. Following an initial screening visit, eligible participants completed baseline assessments, including self-report surveys and the social affiliation task. In a separate visit, participants underwent functional magnetic resonance imaging (fMRI) and completed the SID task. EMA was completed for 5 days following the baseline assessment and before the MRI visit. Immediately following the MRI visit, participants were randomized 1:1 to AMP or SMT. Randomization was stratified according to sex assigned at birth and social connectedness (SCSR ≥ 60 vs. ≤ 59). Treatment assignment was blinded to experimental personnel (e.g., confederates, fMRI operators) but not to participants or treating clinicians. Following treatment, participants completed all measures and tasks administered in the baseline visits, with the MRI visit completed first. EMA was completed for 5 days following the post-assessment MRI visit; following EMA, participants completed the self-report surveys and social affiliation task. Participants received monetary compensation for all assessment (but not treatment) sessions. All study procedures involving human participants were performed in accordance with ethical standards of the University of California San Diego Human Research Protection Program and with the Code of Ethics of the World Medical Association (Declaration of Helsinki). See Supplemental Figure 2 for a procedural diagram.

### Analytic Plan

#### Aim 1: Analysis of Primary Target Engagement Outcome

To facilitate replication, we followed the same fMRI acquisition, preprocessing, and analysis pipeline as in the prior trial (Taylor et al., 2024). See Supplement for fMRI acquisition and individual level analysis. We conducted a generalized linear model in AFNI (3dLME) (Chen et al., 2013) using voxel-wise activation data in the striatum (Harvard-Oxford anatomical mask of ventral and dorsal striatum) during social reward anticipation trials (any reward vs. implicit baseline). The model compared activation across groups (AMP vs. SMT) over treatment (pre, post). Results were corrected for multiple comparisons at the cluster level (voxel-wise *a priori* probability of .005 with corrected cluster-wise activation probability of 0.05, k=4 contiguous voxels, see Supplement). All randomized participants who had completed a baseline scan were included in the analysis of the primary outcome (intent-to-treat). Data from 8 participants were excluded during quality assessment (blinded to treatment condition) due to poor quality (n=5) or missing data (n=3, >50% missing). Finally, we conducted a generalized linear mixed-model sensitivity analysis to account for the possibility of overly influential datapoints without removing them using AFNI: 3dGLMM. This approach allowed for the modeling of extreme values via the Student’s t-distribution to reduce undue influence of outliers.

### Aim 1: Analysis of Secondary Target Engagement Outcomes

Social affiliation task outcomes reflecting social reward sensitivity (i.e., post-conversation positive affect and social approach behaviors) were analyzed using linear regression models. Separate models were fit for each outcome with pre-to-post treatment change score as the dependent variable and treatment arm (AMP vs. SMT) as the independent variable, covarying for baseline scores, sex at birth, and social connectedness (SCSR). All subjects with baseline and at least one post-baseline measure were included in current analyses (modified intent-to-treat).

### Aim 2: Analysis of Target Engagement Correlating with Clinical Outcomes

For target engagement measures of social reward sensitivity that demonstrated significant change over treatment, we examined whether changes in social reward sensitivity were associated with changes across measures of social connection: (1) a composite score of NIH Toolbox Friendship and Loneliness surveys (primary clinical outcome), (2) participant and partner connectedness following the social affiliation task (secondary clinical outcomes), (3) self-report global surveys of social support and satisfaction in social domains (exploratory clinical outcomes), and (4) EMA of average connectedness and loneliness (exploratory clinical outcomes). To account for baseline scores and regression to the mean, we first computed residualized change scores for each variable by regressing change scores onto corresponding baseline scores using ordinary least squares regression. We then conducted Spearman’s correlations across the full sample between change scores of the two measures of social reward sensitivity and change scores of the connectedness measures.

### Exploratory Analysis of Change in Social Connection Outcomes

Although this study was not designed nor powered *a priori* to conduct a head-to-head efficacy comparison of treatment arms on social connection outcomes, we conducted exploratory analyses to examine AMP and SMT treatment effects on NIH Toolbox and PROMIS outcomes (i.e., loneliness, friendship, perceived social support, satisfaction with social roles and activities, and satisfaction with participation in discretionary social activities) to establish a preliminary efficacy signal and inform selection of clinical efficacy assessments for future work. We conducted separate linear regression models to explore change between arms across treatment (see Supplemental Methods).

### Baseline Group Comparison

We analyzed baseline differences between treatment arms on demographic and clinical variables. Categorical variables were analyzed using Fisher’s exact test and continuous variables were analyzed using Wilcoxon’s rank sum test.

### Effect Size Computation

Between group (AMP vs. SMT) effect sizes were calculated by standardizing the model estimated difference in change from baseline between AMP and SMT (AMP-SMT) by the residualized standard deviation from the fitted model. Within group effect sizes were calculated by standardizing the model-estimated mean change from baseline for each treatment arm by the residualized standard deviation from the fitted model.

### Power Analysis and Sample Size Determination

The study was *a priori* powered assuming 15% attrition and alpha=0.05 using a two-sided, two-sample t-test. We planned to enroll and randomize approximately 100 subjects to have an evaluable sample size of 86 (43 subjects per arm), to provide 80% power to detect a standardized mean difference of change between groups of 0.61. Aim 2 had 80% power to detect a small-to-medium association (f2=0.08) between target engagement and change in social connection, with alpha=0.05.

### Transparency and Openness

We report how we determined our sample size, data exclusions, and all manipulations in the study, and we follow Journal Article Reporting Standards (Appelbaum et al., 2018). This trial was preregistered (https://clinicaltrials.gov/study/NCT04945239). FMRI data were analyzed using AFNI, non-fMRI data were analyzed using R version 4.4.2. Requests for deidentified data, analysis code, treatment manuals, and research materials should be made to the corresponding author.

## Results

### Preliminary Analyses

Participants were randomized into AMP (n=55) or SMT (n=54) and their progress throughout the trial is summarized in Figure 1 (CONSORT Diagram)^3^. Treatment groups did not significantly differ on any baseline demographic or clinical characteristics (see Table 1). There were 45/55 (81.8%) AMP completers and 44/54 (81.5%) SMT completers. There was high treatment adherence across treatment arms (see Supplemental Results). Treatment arms did not significantly differ on treatment credibility (p=.273) or expectancy (p=.244), homework compliance rated by therapist (p=.338) or participant (p=.511), or working alliance rated by therapist (p=.542) or participant (p=.558). Four adverse events were reported after randomization (n=1 AMP; n=3 SMT); all were deemed definitely unrelated to treatment.

**Figure 1.**
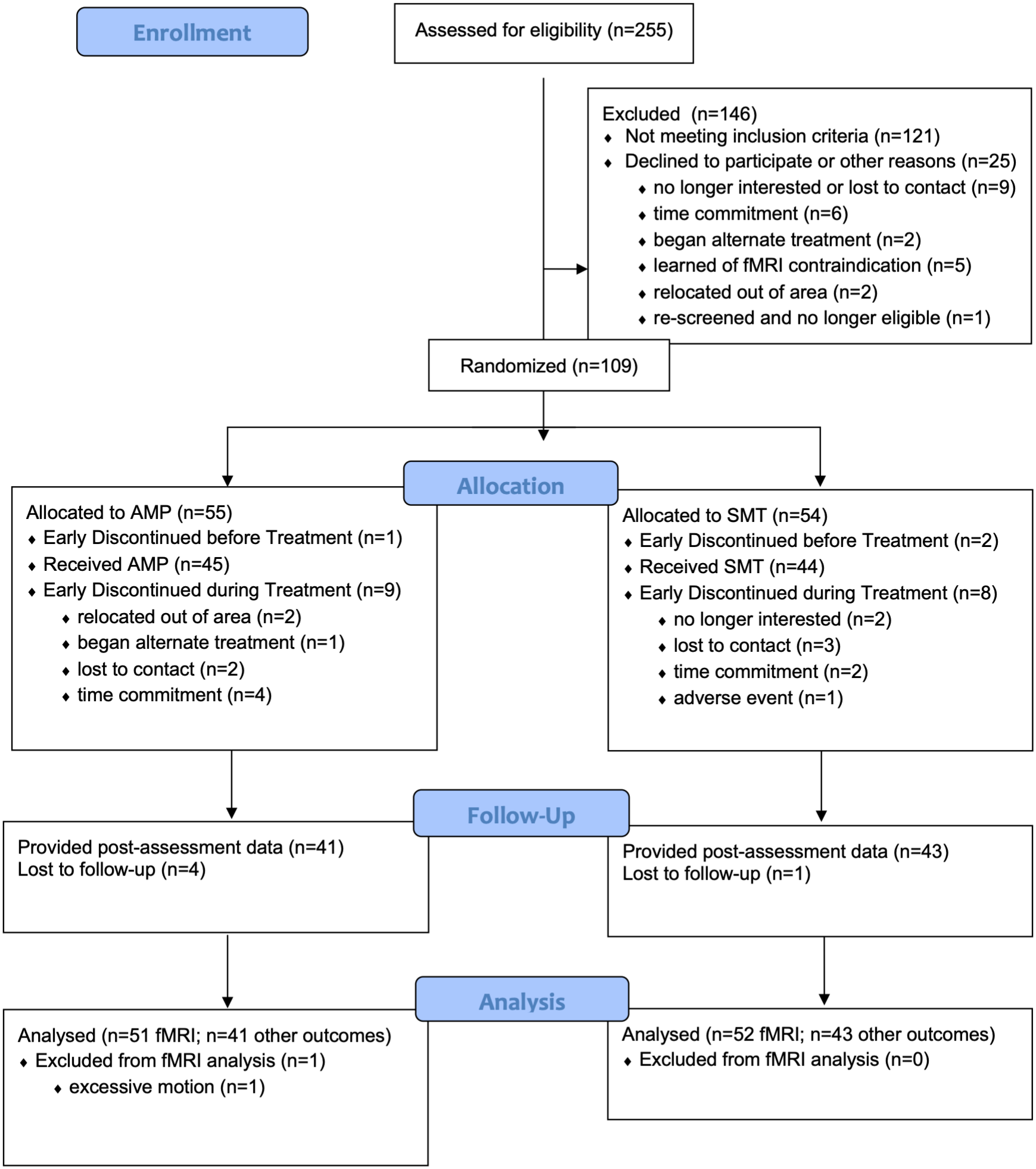
CONSORT flow diagram summarizing participants’ progress throughout the study.

### Aim 1: Social Reward Sensitivity Target Engagement Primary Target Engagement Outcome

A Group by Time linear mixed effects analysis revealed a significant Group by Time interaction effect in several ventral and dorsal striatal regions (see Table 2). This effect was primarily accounted for by pre- to post-treatment reductions in striatal activation within the SMT group, potentially due to baseline differences in striatal activation between AMP and SMT participants (Figure 2). The generalized linear mixed-model (GLMM) sensitivity analysis conducted to mitigate the influence of extreme values revealed no significant between group effects; however, activation within four clusters in the dorsal striatum significantly decreased pre-to-post treatment in the SMT group, while no significant activation changes were observed for AMP (see Supplemental Results).

**Figure 2.**
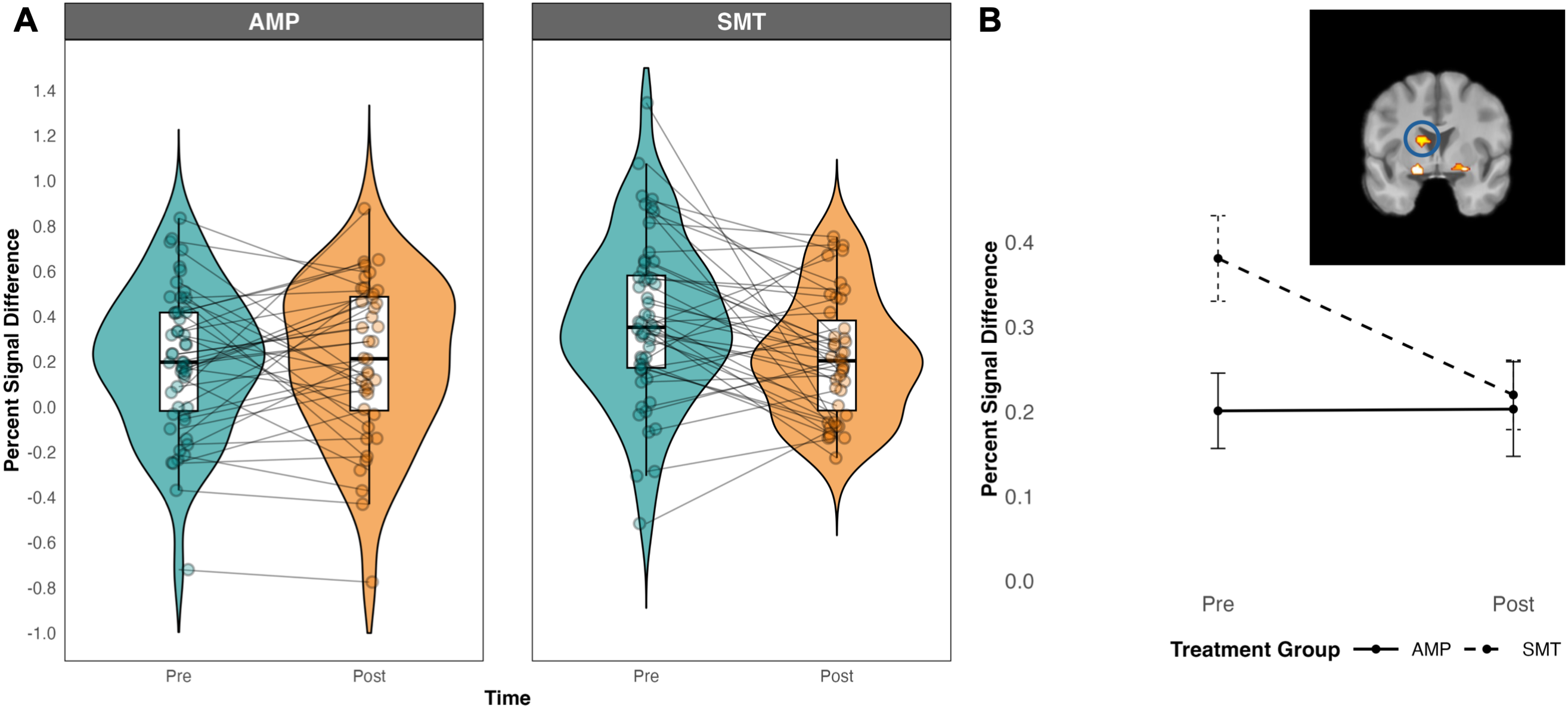
Striatal activation pre-treatment to post-treatment during anticipation of social reward in the social incentive delay task visualized A) within each treatment arm and B) across arms pre- to post-treatment. *Note.* AMP = Amplification of Positivity; SMT = Stress Management Training. Percent signal difference reflects change in striatal activation (right caudate, k=64, x=14, y=8, z=13) from pretreatment to posttreatment during anticipation of social reward from the largest cluster emerging from the Group (AMP vs. SMT) X Time (pretreatment, posttreatment) linear mixed-effects model (see Table 2). A) Grey lines show individual participant trajectories. B) Solid line reflects AMP, dashed line reflects SMT.

**Table 2.**
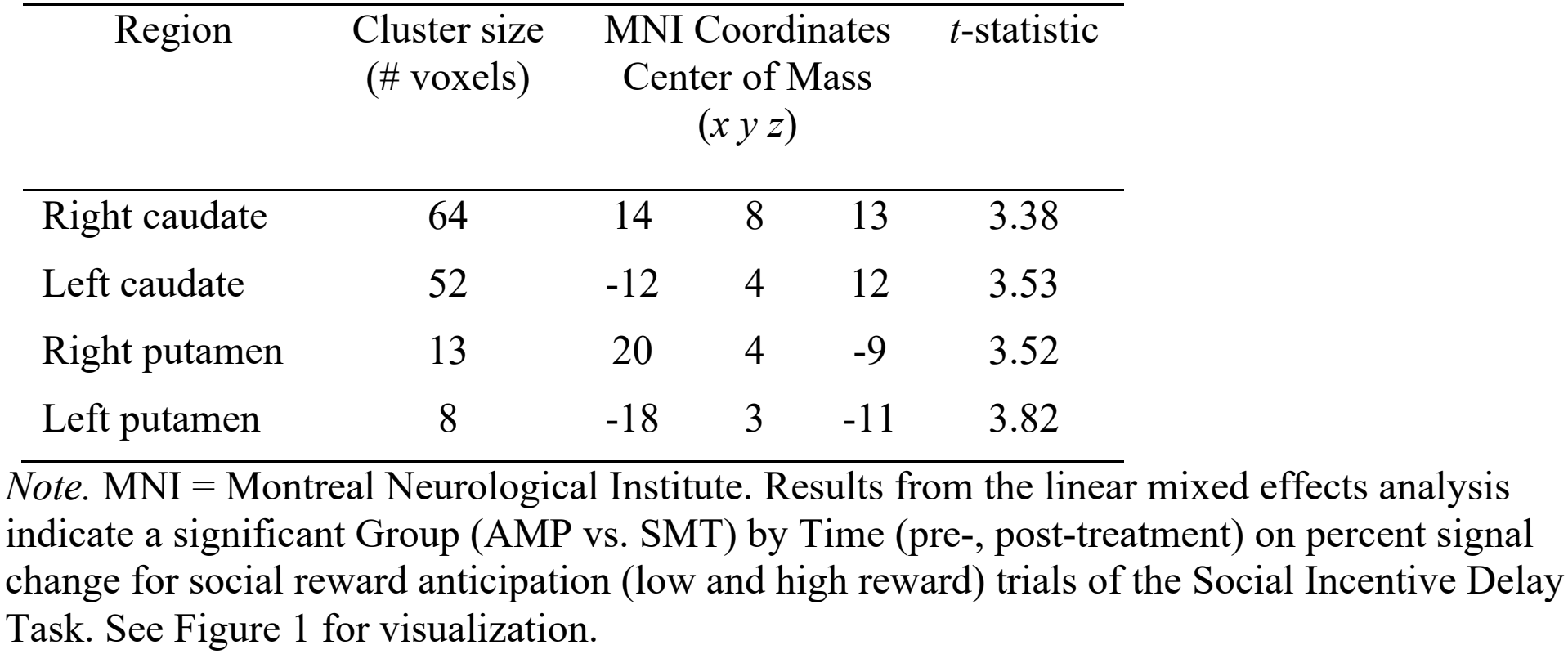
Regions of interest analysis within the striatum showing significant Group x Time effects during social reward anticipation.

| Region | Cluster size (# voxels) | MNI Coordinates Center of Mass<br>(*x y z*) |  |  | *t*-statistic |
|---|---|---|---|---|---|
| Right caudate | 64 | 14 | 8 | 13 | 3.38 |
| Left caudate | 52 | -12 | 4 | 12 | 3.53 |
| Right putamen | 13 | 20 | 4 | -9 | 3.52 |
| Left putamen | 8 | -18 | 3 | -11 | 3.82 |

*Note.* MNI = Montreal Neurological Institute. Results from the linear mixed effects analysis indicate a significant Group (AMP vs. SMT) by Time (pre-, post-treatment) on percent signal change for social reward anticipation (low and high reward) trials of the Social Incentive Delay Task. See Figure 1 for visualization.

### Secondary Target Engagement Outcomes

Linear regression models revealed significantly larger pre-to post-treatment increases in social approach behaviors for AMP vs. SMT participants (difference in mean change=3.50, 95% CI=1.04–5.96, p=.006, d=0.62). A marginal effect was observed for post-conversation positive affect, such that AMP demonstrated larger increases in post-conversation positive affect vs. SMT (difference in mean change=2.48, 95% CI=-0.33–5.28; p=.083, d=0.38, Figure 3 and Table 3).

**Figure 3.**
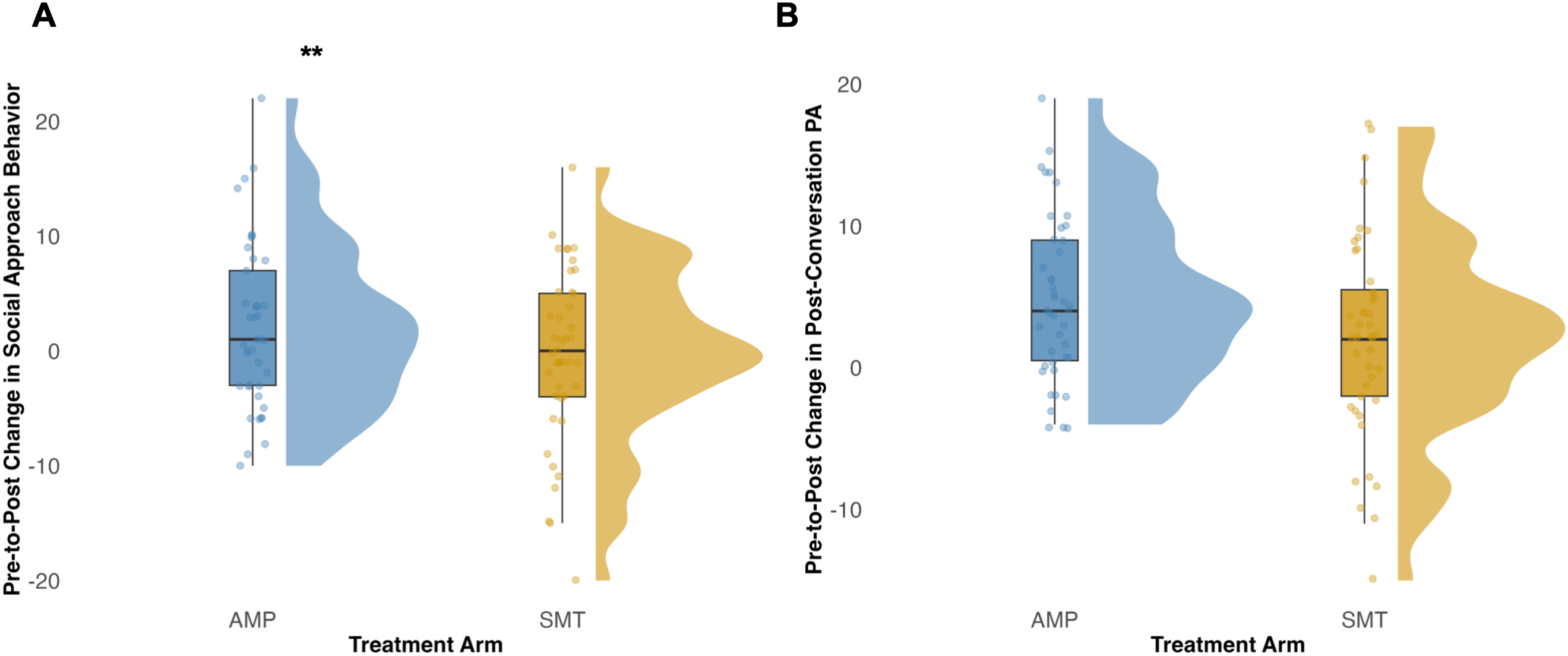
Pre- to post-treatment change by treatment arm for (A) social approach behaviors and (B) post-conversation positive affect in response to the social affiliation task. *Note.* AMP = Amplification of Positivity; SMT = Stress Management Training. PA = positive affect. **p<.01.

**Table 3.** Descriptive summaries of target engagement measures from the social affiliation task at baseline and post-assessment for the AMP (n=43) and SMT (n=43) treatment arms.

| Measure | Baseline<br>*M(SD)* | Post-Assessment<br>*M(SD)* | Change<br>*M(SD)* | Difference in Change (AMP-SMT) | 95% CI | *p* | d<sub>within</sub><br>95% CI | d<sub>between</sub><br>95% CI |
|---|---|---|---|---|---|---|---|---|
| Positive Affect - Post-Conversation |  |  |  | 2.48 | [-0.33, 5.28] | 0.083 |  | 0.38<br>[-0.05, 0.82] |
| AMP | 22.70 (7.46) | 27.56 (8.72) | 4.86 (5.79) |  |  |  | 0.81<br>[0.49, 1.12] |  |
| SMT | 24.20 (7.80) | 26.35 (9.66) | 2.15 (7.18) |  |  |  | 0.42<br>[0.10, 0.75] |  |
| Social Approach Behavior |  |  |  | 3.50 | [1.04, 5.96] | 0.006 |  | 0.62<br>[0.19, 1.06] |
| AMP (n=41)<sup>1</sup> | 33.07 (6.81) | 35.19 (4.14) | 2.11 (7.28) |  |  |  | 0.45<br>[0.12, 0.77] |  |
| SMT (n=43) | 31.79 (7.21) | 31.44 (7.24) | -0.35 (7.56) |  |  |  | -0.18<br>[-0.50, 0.15] |  |

*Note.* AMP = Amplification of Positivity. SMT = Stress Management Training. Change reflects the difference from baseline (post-treatment minus pre-treatment). Effect sizes (Cohen’s *d*) were quantified by computing within- and between-group effect sizes (AMP > SMT). <sup>1</sup>Social approach behavior outcomes were missing for two subjects.

### Aim 2: Association Between Social Reward Sensitivity Target Engagement and Improvements in Social Connectedness

#### Primary Clinical Outcome

Treatment-related increases in social reward sensitivity measured by the social affiliation task revealed significant associations with improvements in social connection across both treatment groups (see Table 4). The primary clinical outcome of change (NIH Toolbox Loneliness and Friendship composite) was positively associated with change in post-conversation positive affect (r_s_=.27, p=.013), but not social approach behaviors (r_s_=.11, p=.309). Given no evidence of AMP-related striatal engagement to social reward, associations between changes in neural activation with changes in social connection were not examined.

**Table 4.** Spearman’s rank correlations between social reward sensitivity and social connection outcomes across treatment groups.

|  | Positive Affect- Post-conversation | Social Approach Behaviors |
|---|---|---|
| **Primary social connection outcome** |  |  |
| NIH Toolbox Composite | .271* | .114 |
| **Secondary social connection outcomes** |  |  |
| Desire for Future Interaction- participant | .451*** | .175 |
| Desire for Future Interaction- confederate | .311** | .744*** |
| **Exploratory social connection outcomes** |  |  |
| Satisfaction with Discretionary Social Activities | .271* | .285** |
| Satisfaction with Social Roles and Activities | .264* | .173 |
| Perceived Social Support | .213 | .162 |
| Momentary Connectedness | .210 | .246* |
| Momentary Loneliness | -.211 | .100 |

*Note*. \*p<.05, \*\*p<.01, \*\*\*p<.001.

### Secondary Clinical Outcome

Change in participant and confederate desire for future interaction was positively associated with change in post-conversation positive affect across treatment groups (r_s_=.45, p<.001; r_s_=.31, p=.005, respectively). Confederate desire for future interaction, but not participant, was positively correlated with change social approach behaviors (r_s_=.74, p<.001).

### Exploratory Outcomes

#### Social support and satisfaction

Across treatment groups, satisfaction with discretionary social activities and social roles were positively correlated with change in positive affect (r_s_=.27, p=.013; r_s_=.26, p=.015, respectively). Satisfaction with discretionary social activities, but not social roles, was positively correlated with change in social approach behavior (r_s_=.29, p=.009; r_s_=.17, p=.120, respectively). Change in perceived social support was not significantly associated with positive affect or social approach behaviors, though associations were in the direction of other social outcomes. See Table 4.

#### Momentary connectedness and loneliness

There were no significant associations between EMA loneliness and post-conversation positive affect or social approach behaviors (r_s_=- .21, p=.055; r_s_=.10, p=.378, respectively). Change in EMA connectedness was significantly associated with change in social approach behaviors (r_s_=.25, p=.027), but not post-conversation positive affect (r_s_=.21, p=.057).

### Exploratory Efficacy Analyses: Change in Social Connection

AMP participants demonstrated significantly greater improvements in satisfaction with discretionary social activities relative to SMT (d=.43). No significant group-differences emerged for the NIH Toolbox composite and other PROMIS social measures. Small-to-medium between-group effect sizes favored improvements in the AMP group relative to SMT for loneliness, perceived support, and satisfaction with social roles and activities (d=0.13-0.32). A small between-group effect size favored improvements in SMT vs. AMP for perceived friendship availability (d=0.20). For within-group effects, AMP demonstrated large improvements in loneliness, friendship, and both social satisfaction measures, and medium-sized improvements in perceived social support. SMT demonstrated large improvements in loneliness and friendship, medium-sized improvements in both social satisfaction measures, and small improvements in perceived support (Supplemental Table 3). The largest between group effects were observed for social satisfaction measures (d=0.32 to 0.43), favoring AMP (Supplemental Table 5).

## Discussion

The current randomized controlled experimental therapeutics trial evaluated whether Amplification of Positivity (AMP), a psychosocial intervention designed to upregulate positive valence processes, engaged social reward sensitivity compared to Stress Management Training (SMT), and whether social reward target engagement was associated with improved social connection. Contrary to our primary hypothesis, AMP did not replicate previously observed increases in striatal activation during social reward anticipation. AMP did, however, produce greater increases in observer-rated social approach behaviors during a standardized affiliation task, together with marginally larger increases in post-conversation positive affect relative to SMT. Treatment-related increases in these behavioral and affective indicators of social reward sensitivity were associated with improvements across several domains of social connection.

Exploratory efficacy analyses revealed medium-to-large improvements in social connection across both treatments, with AMP showing the largest separation from SMT on increases in satisfaction with social roles and discretionary social activities.

Contrary to our primary hypothesis and prior findings (Taylor et al., 2024), AMP did not preferentially increase striatal activation during social reward anticipation relative to SMT. Instead, significant group by time interaction effects across several striatal regions were largely accounted for by reductions in SMT from an initially elevated baseline relative to AMP. A sensitivity analysis did not reveal significant between-group effects, nor within-group changes in striatal activation following AMP, but did identify decreasing activation across several striatal regions following SMT. The most direct interpretation of these findings is that AMP does not reliably engage neural processes involved in social reward anticipation as measured in the current work. Concerns have been raised, however, about the reliability of task-based fMRI, including incentive delay tasks similar to the SID (i.e., those using monetary reward; (Demidenko et al., 2024), particularly in region of interest (ROI) analyses (Elliott et al., 2020). Prior clinical trials in affective disorder samples enriched for anhedonia found sizeable pre- to post-assessment reductions in striatal activation to monetary reward in placebo control groups, alongside modest (Krystal et al., 2020) or no increases (Ventorp et al., 2026) in striatal activation following treatment with dopamine targeted pharmacotherapies, which were otherwise shown to improve self-reported and behavioral measures of reward and anhedonia (Pizzagalli et al., 2020). Those findings were interpreted to suggest that the dopamine targeted pharmacotherapies preserved neural engagement to reward by protecting against task habituation. The pattern of striatal activation changes in AMP vs. SMT is reminiscent of those prior trials; however, baseline differences in activation complicate interpretation. Regardless, there is a need for more reliable methods of ascertaining neural engagement during reward processing using task-based fMRI.

Although the phased experimental therapeutics study design required the identification of one primary region of interest as a treatment target to inform initial go/no-go decisions (Insel, 2015), ROI analyses simplify complex patterns of activation and ignore broader neurocircuitry activated during social reward processing (Martins et al., 2021). Beyond the fMRI signal itself, the social incentive delay (SID) task may not fully elicit social connection mechanisms that are engaged by AMP. The SID task assesses neural responses to anticipated reward from standardized social stimuli without requiring reciprocal social interaction. Participants may therefore be less motivated to engage with these unfamiliar social rewards and the task itself may reflect social observation rather than social interaction (Schilbach, 2016). Tasks involving personally relevant social cues (e.g., images of close others; Inagaki et al., 2016) or more dynamic social engagement (e.g., self-disclosure; Tamir & Mitchell, 2012) may more effectively engage the neural systems underpinning social connection impairments and AMP-related effects.

In contrast to the neural findings, AMP replicated target engagement in response to the social affiliation task, demonstrating greater increases in observer-rated social approach behavior relative to SMT. Social approach behaviors including self-disclosure, active engagement, and responsiveness are essential for building and maintaining healthy social connections and represent key drivers of others’ motivation to connect with us (Laurenceau et al., 1998).

Repeated practice of AMP activities including expressing gratitude, sharing positive experiences, and engaging in kind acts for others may activate a repertoire of approach behaviors that increase opportunities for rewarding social exchanges. In the current study, social approach behavior was rated by independent observers who were blinded to treatment assignment, suggesting AMP-related changes were observable to others within a social affiliation context. Pre- to post-treatment increases in social approach behavior were strongly associated with increases in confederates’ desire for future interaction and were also associated with increases in global participant reports of satisfaction with discretionary social activities and momentary connectedness. To the extent that the structured social affiliation task provides a sampling of interpersonal behavior that extends to social contexts and relationships outside of the laboratory, the current findings suggest AMP may promote behaviors that elicit positive responses from others and improve the quality of social connection opportunities, consistent with patient perspectives (Satchwell et al., 2025).

Increases in positive affect following the affiliation task were observed from before to after both AMP and SMT, with AMP showing a small-to-medium sized, marginal advantage over SMT. Across both interventions, increases in positive affect showed a consistent pattern of associations with improvement in social connection outcomes, including the primary friendship and loneliness composite, participant and confederate desire for future interaction, and satisfaction with social roles and discretionary activities. Those findings converge with prior work linking positive emotional responses during social interaction with beneficial interpersonal outcomes (Algoe, 2019; Taylor, Pearlstein, et al., 2017; Vittengl & Holt, 2000). Greater capacity to experience positive affect during social interaction may reinforce both current engagement and motivation to pursue future affiliation opportunities. It may also elicit positive responses from others, thereby increasing exposure to social reward.

Change in positive affect (cf. social approach behavior) was more consistently associated with change in social connection measured across multiple contexts, possibly reflecting attenuation due to different informants for social approach behavior and social connection. It is also possible that affective changes may influence patient perceptions of their social connections more readily, whereas behavioral changes in social approach may influence social connection opportunities more gradually and may differ across relationship partners, social contexts, and frequency of social encounters. A similar pattern of (non-significant) associations was observed between social reward target engagement and EMA measures of loneliness and global reports of perceived emotional support. These less robust associations may reflect diminished sensitivity of the outcome measure or suggest that different aspects of social connection depend on different processes or change over different timescales.

Exploratory analyses examining changes in key clinical outcomes over treatment revealed that both AMP and SMT demonstrated significant improvement across multiple domains of social connection, including loneliness, perceived friendships, and satisfaction in social domains. Improvements on the primary clinical outcome of loneliness (large effects) and perceived friendships (large effects) were remarkably comparable in AMP vs. SMT, and the unexpected degree of improvement observed in SMT warrants consideration. Stress management strategies may indirectly improve social connection by reducing the burden imposed by stress, increasing the time, energy, or emotional capacity available for relationships and reducing interpersonal conflict. SMT participants also commonly scheduled time for social and leisure activities as part of their time management and personal organization activities. Additionally, we cannot rule out the influence of non-specific treatment effects in both AMP and SMT that may have contributed to improvements in perceived social connection. In contrast, between-group effect sizes favored AMP most clearly for satisfaction with discretionary social activities and social roles. Those findings underscore the potential value of considering the multifaceted nature of social connection in treatment development and evaluation (Holt-Lunstad, 2024) and suggest that changes in one domain (e.g., loneliness) may not correspond with similar magnitude changes in other domains (e.g., satisfaction). They also suggest that treatments vary in the degree to which they impact specific vs. multiple social domains. That AMP showed comparable improvements to SMT on measures assessing the function domain of social connection (e.g., perceived friendships, loneliness) and larger gains on measures assessing the quality domain (e.g., satisfaction) needs replication; however, it suggests potentially important differences in the strategies that effectively influence outcomes within and across different social connection domains. The magnitude of improvements across both interventions is promising given the brief, 6-session treatment duration, which could support scalability and future deployment in various settings (e.g., integrated behavioral health in primary care; Mullen et al., 2024).

Findings from this study should be considered in the context of the following limitations. First, social connection is inherently difficult to recreate and measure within a laboratory setting, and thus, our measures of social reward sensitivity may not fully capture the mechanisms underlying real-world social impairments. Second, this trial occurred during phases of the COVID-19 pandemic. Treatments were therefore administered via telehealth. Social distancing and heightened threats to the health of oneself or loved ones may have impacted participants’ ability to fully engage in treatment and practice skills related to building social connection.

Third, treatment targets and outcomes were only assessed before and immediately following treatment, limiting conclusions about longer-term effects. Finally, the current study explored social reward sensitivity as one potential mechanism underlying social disconnection across a heterogenous transdiagnostic sample. Future work should consider more individualized approaches to treatment target identification, as well as multiple candidate pathways contributing to social disconnection that may require distinct or complementary treatment approaches.

## Conclusion

Findings from the current experimental therapeutics trial build on prior work demonstrating that AMP engages key behavioral processes shown to be critical for social connection, and that changes in behavioral and affective indicators of social reward sensitivity were associated with improvement across several domains of social connection. Though a reliable functional neuroimaging candidate mechanism underlying changes in AMP was not confirmed, findings overall support continued examination of social reward as a viable treatment target, and AMP as a treatment, for improving social connection in internalizing disorders.

## Data Availability

All data produced in the present study are available upon reasonable request to the corresponding author.

## Acknowledgements

We would like to thank the many individuals who helped make this research possible: Michelle Behrooznia, Eliza Davidson, Cara Dochat, Samantha Adams, Madeleine Rassaby, and Amanda Khan for serving as study therapists; Alexis Roach, Alex Skupny, Taylor Smith, and Kaitlin Latta for conducting diagnostic interviews; Taylor Smith, Alexis Roach, Alex Skupny, and Margaret Satchwell, for overseeing project management; and the many student and post-baccalaureate volunteers for their help with recruitment, screening, data collection and management. We are grateful to Drs. Maureen Whittal and Sheila Woody for sharing the Stress Management Training manual with us for use in the current trial.

## Notes

### Competing Interest Statement

Charles T. Taylor declares that in the past 3 years he has been a paid consultant for Bionomics/Neuphoria Therapeutics, AtaiBeckley, Engrail Therapeutics, and Gedeon Richter, and has received payment for editorial work for UpToDate, Inc. Murray B. Stein declares that in the past 3 years he has received consulting income from Abbvie, ataiBeckley, Ananda Scientific, BigHealth, Biogen, Bionomics/Neuphoria, Boehringer Ingelheim, EmpowerPharm, Engrail Therapeutics, Jazz Pharmaceuticals, Karuna Therapeutics, Lundbeck, Lykos Therapeutics, Newleos Therapeutics, Orion Pharma, Otsuka US, PureTech Health, Roche/Genentech, Sage Therapeutics, Seaport Therapeutics, Sensorium Therapeutics, and Transcend Therapeutics. Dr. Stein has stock options in EpiVario, Newleos Therapeutics, and Oxeia Biopharmaceuticals. He has been paid for his editorial work on Biological Psychiatry (Deputy Editor), and UpToDate (Co-Editor-in-Chief for Psychiatry). All other authors declare no conflicts of interest.

### Clinical Trial

NCT04945239

### Author Declarations

IRB of University of California San Diego gave ethical approval for this work.

