## Supplemental Materials for "Targeting Social Reward Sensitivity to Improve Social Disconnection in Anxiety and Depression: A Randomized Controlled Trial of Amplification of Positivity versus Stress Management Training"

Spaulding et al.

**Methods**

**Participants**

***Recruitment***

Participants were recruited through UCSD Primary Care Clinics and through posted announcements in community and online settings (e.g., flyers, social media, ResearchMatch.org). Recruitment through primary care involved sending an IRB-approved letter via the electronic health record to patients who screened positive for anxiety (Generalized Anxiety Disorder [GAD]-7 ≥ 10; Spitzer et al., 2006) or depression (PHQ-9 ≥ 10; Kroenke et al., 2001) during their last visit and who consented to being contacted for research studies. The GAD-7 was used for initial pre-selection because it was the anxiety scale administered to patients as part of their routine primary care screening. The cutoff of 10 has high sensitivity and specificity for identifying patients diagnosed with social anxiety disorder, panic disorder and post-traumatic disorder, in addition to generalized anxiety disorder.

***Exclusion Criteria***

Exclusion criteria were concurrent psychotropic use; concurrent, empirically supported psychosocial treatment (unless 12-week stability criteria were met); active suicidal ideation with intent; history of major neurological disorder or moderate to severe traumatic brain injury; severe or unstable medical conditions; past year moderate to severe alcohol or cannabis use disorder, or mild to severe substance use disorder (all other drugs); bipolar I or psychotic disorders; non-correctable vision/hearing problems; or MRI contraindications.

**Treatment**

***Amplification of Positivity (AMP)***

AMP is a manualized, clinician-delivered psychosocial intervention comprised of three core elements: (1) increasing exposure and responsiveness to positive events; (2) practicing gratitude; and (3) engaging in kind or generous acts towards others (Taylor et al., 2024). Participants completed 6 sessions over 8 weeks, with an off-week between sessions 4 and 5, and 5 and 6. Sessions were 60 minutes with an additional 30 minutes allotted in session 1 for treatment orientation. Each session followed a traditional behavioral treatment regimens structure, including reviewing homework completion of the prior week’s exercises, troubleshooting issues that arose during exercise completion, introducing material about a new activity to encourage positive emotions, and planning between-session exercises. Group clinical supervision occurred weekly to review ongoing cases and monitor treatment adherence. See Supplemental Table 1 for a summary of each treatment module by arm.

***Stress Management Training (SMT)***

SMT is a manualized, clinician-delivered psychosocial intervention designed to assist clients in developing skills to more effectively cope with stress. It was based on components of a manualized protocol evaluated in prior work (Whittal et al., 2010). All therapy sessions focused on two primary modules: progress muscle relaxation and organizational skills. Participants complete daily self-monitoring forms to identify current, ongoing stressors to address in session. Sessions were 60 minutes with an additional 30 minutes allotted in sessions 1 for treatment orientation. Each session followed a traditional structure for behavioral therapies, including review of daily self-monitoring form, review of previous session and completion of the prior week’s exercises, introduction or continuation of stress management skills (i.e., organizational skills or relaxation skills), and planning between-session exercises. Relaxation skills included progressive muscle relaxation; organizational skills included identifying structure for personal organization (e.g., daily agenda, prioritization, breaking tasks into smaller components), addressing procrastination and avoidance, and time management.

***Therapists***

Therapists were a licensed marriage and family therapist, a postdoctoral fellow (PhD in clinical psychology), and four doctoral students in clinical psychology.

**Measures**

***Eligibility and Sample Characterization***

The following measures were administered to determine eligibility. The 20-item Social Connectedness Scale–Revised (SCS-R) (Lee et al., 2001) was administered to determine evidence of social disconnection. The SCS-R measures a psychological sense of belonging, or how individuals cognitively construe interpersonal closeness with others in their social world. The SCS-R uses a 6-point rating scale (1 = strongly disagree to 6 = strongly agree). Sample items include “I am able to connect with other people”; “I feel close to other people”; and “I don’t feel I participate with anyone or any group” (reverse scored). The scale range is 20-120. To measure anxiety and depressive symptoms for eligibility determination the Overall Anxiety Severity and Impairment Scale (OASIS (Norman et al., 2006) and the Patient Health Questionnaire-9 (PHQ-9) (Kroenke et al., 2001a) were used. The OASIS is a 5-item scale that measures the frequency and severity of anxiety symptoms, as well as level of avoidance, work/school/home interference, and social interference associated with anxiety during the past 2 weeks. The PHQ-9 is a self-reported scale that scores each of the 9 DSM depression criteria as “0” (not at all) to “3” (nearly every day) during the past 2 weeks. Functional interference due to anxiety or depression was assessed using the 3-item Sheehan Disability Scale (SDS) (Sheehan et al., 1996). The SDS measures interference with work/school, social life/leisure activities, and family life/home responsibilities. Respondents indicate how much their symptoms have disrupted their activities in each domain ranging from 0 (not at all) to 10 (extremely). Global impairment scores range from 0-30.

***Primary Target Engagement Outcome—Social Incentive Delay Task***

Participants completed the SID task (Spreckelmeyer et al., 2009) to measure changes in neural activation during social reward anticipation from pre- to post- treatment. In the task, participants were given the opportunity to either gain social reward or avoid social punishment (within separate trial blocks) following an on-time response to a target symbol. Distinct cues preceding the target symbol indicated to the participant whether to anticipate a social reward, punishment, or neutral outcome. Low and high levels of reward or punishment were designated via one or three lines, respectively, inside the appropriate cue. Participants gained low and high levels of social reward if their reaction to the target symbol was performed on time (i.e., hit response during the target display) and received the control stimulus if they reacted too slowly (i.e., miss response after the target disappeared). Social reward and punishment were presented in the form of pictures of individuals with varying intensities of positive (smiling) and negative (angry) facial expressions, respectively. During reward blocks, a blurred facial control stimulus served as the neutral cue if the participant did not respond quickly enough. During punishment blocks, the neutral stimulus was shown if participants responded on-time to the target, otherwise an angry facial expression was presented. Reward and punishment trials were presented in two separate blocks of 54 trials counterbalanced across participants; within each block, the order of cues was pseudo-randomized. Participants completed 2 runs of the task. Between blocks, participants rated the valence and arousal of their current affective state using the Self-Assessment Manikin (Bradley & Lang, 1994). Each trial included a presentation of the cue on the center of the screen (250ms display), a delay period (2250-2750 ms, jittered), the target symbol (presented for 250 milliseconds at the start of the task and individually adjusted thereafter depending on participant performance), anticipation phase (300ms), and receipt of the reward, punishment, or neutral cue (1650ms). The task difficulty was adjusted based on the participant’s reaction time and approximate hit rate of 66%. The primary outcome was change in neural activation during social reward anticipation trials vs. implicit baseline.

***Secondary Target Engagement Outcomes—Social Affiliation Task***

Participants completed a conversation task with a same sex, trained experimental assistant (confederate) intended to induce closeness between unacquainted partners (Hoffman et al., 2021; see Aron et al., 1997 for the original task). The task was delivered using HIPAA-compliant Zoom to all participants throughout the trial to mitigate concerns about the spread of COVID-19. Conversation partners alternated responding to a series of three question sets, 6 minutes each, with each question set gradually increasing in level of intimacy. Each interaction started with the confederate reading aloud and answering the first question, followed by the participant’s response to the same question. The participant then responded first to the next question, followed by the confederate response (and so on). Participants were randomly assigned to one of two different affiliation-building question sets at baseline and completed the other set at post-assessment to reduce practice effects. A different same sex confederate was used at pre- and post-assessment to standardize familiarity effects across assessments. An experimenter informed the participant that they would be getting to know an assistant who worked in the lab (i.e., the confederate) before the start of the task. With the confederate present, the experimenter stated that the purpose of the task was to get to know one another by answering a series of questions about themselves. The experimenter then started a video recording of the dyad and exited the virtual Zoom room. The conversation ended after 18 minutes. Immediately following the conversation, the participant and confederate privately completed post-interaction measures.

Primary measures of social reward sensitivity from the affiliation task included: (1) Participant-reported positive affect measured after the interaction using the Positive and Negative Affect Schedule (PANAS) State version (Watson et al., 1988) and (2) Participant affiliative (social approach) behavior rated by confederates using a 5-item scale (i.e., talk openly about yourself, convey interest in your partner, appear actively engaged in the conversation, appear friendly, talkative) ranging from 1 (*not at all*) and 7 (*very much*) (Hoffman et al., 2021; Taylor & Alden, 2011).

***Primary Clinical Outcome—NIH Toolbox Companionship Scales***

Participants completed the NIH Toolbox Companionship Scales (Cyranowski et al., 2013), including the 8-item Friendship Survey, which measures self-reported perceptions of the availability of friends or companions with whom to interact or affiliate, and the 5-item Loneliness Survey, which measures the perception that one is alone, lonely or socially isolated from others. Items are answered on a 5-point scale, 1 (Never) to 5 (Always). The scales range from 8-40 (Friendship) and 5-25 (Loneliness). Measures were completed weekly throughout treatment.

***Secondary Clinical Outcomes***

**Desire for Future Interaction.** Desire for Future Interaction (DFI; Coyne, 1976; Pearlstein et al., 2019; Taylor et al., 2017) was measured following the social affiliation task using eight items that assess the extent to which a person would be willing to engage in a variety of social activities with their interaction partner (or someone similar) in the future. This measure was completed by the participant as well as the confederate.

***Exploratory Clinical Outcomes***

**Perceived Social Support.** The NIH Toolbox V20 Emotional Support (Cyranowski et al., 2013) was administered to assess the extent to which an individual feels cared for and has access to empathetic resources through others. Participants responded to items (e.g., “I have someone I trust to talk with about my feelings.”) based on their experiences within the past month. Responses are captured on a 5-point Likert scale ranging from 1 (Never) to 5 (Always), where higher scores indicate a more robust perceived emotional support network. Total scores for this 8-item instrument are summed, with higher values indicating greater perceived emotional social support.

**Satisfaction with Social Roles and Activities.** The PROMIS v1.0 - Satisfaction with Social Roles and Activities - Short Form 8a (Hahn et al., 2010) was used to measure participants’ subjective satisfaction with their performance in daily social roles and activities, including work, family, and leisure, during the past seven days (e.g., “I am satisfied with my ability to do things for my family.”). Items are answered using a 5-point Likert scale ranging from 1 (Not at all) to 5 (Very much). Total scores for this 8-item instrument are summed, with higher values indicating greater levels of satisfaction with social role performance.

**Satisfaction with Participation in Discretionary Social Activities.** The PROMIS v1.0 - Satisfaction with Participation in Discretionary Social Activities - Short Form 7a (Hahn et al., 2010) was used to measure participants’ subjective satisfaction with their engagement in elective social interactions during the past seven days (e.g., “I am satisfied with my current level of activities with my friends.”). Items are answered using a 5-point Likert scale ranging from 1 (Not at all) to 5 (Very much). Total scores for this 7-item instrument are summed, with higher values indicating greater levels of satisfaction with one’s discretionary social life.

**Momentary Perceived Connectedness.** Average momentary perceived social connectedness was measured using ecological momentary assessment (EMA). Participants were sent surveys via a web-based survey platform (Tomko et al., 2019) 5 times a day at pseudo-random times for 5 days at baseline and post-treatment. This included a morning survey (sent between 11am-1pm), an afternoon survey (sent between 1pm-3pm), a mid-afternoon survey (sent between 3pm-5pm), an evening survey (sent between 5pm-7pm), and an end of day survey (sent at 8pm). Participants were given 30 minutes to complete the survey. EMA surveys included measures of momentary social connectedness (i.e., “How connected are you feeling right now?”) and loneliness (i.e., “How lonely are you feeling right now?”). Items were answered on a 5-point scale, ranging from 1 (Not at all) to 5 (Extremely). Scores were averaged across 5 timepoints for 5 days to create separate composite scores for momentary connectedness and loneliness at baseline and post-treatment.

***Non-Specific Treatment Measures***

**Treatment Credibility/Expectancy.** Following presentation of the treatment rationale, all participants completed the Credibility and Expectancy Questionnaire (Devilly & Borkovec, 2000), which assesses participant perceptions regarding the logic of the intervention and its perceived likelihood of helping the participant and others with anxiety or depression.

**Working Alliance.** Participants and therapists independently rated their perceptions of the therapeutic relationship on three dimensions (therapeutic goals, tasks, and bond) at sessions 3 and 5 using the Working Alliance Inventory 10-item short form revised (Hatcher & Gillaspy, 2006). Items were rated on 5-point scales ranging from 1 (seldom) to 5 (always).

**Homework Completion- Therapist.** After each session, therapists rated patients’ homework compliance (Leung & Heimberg, 1996; Primakoff et al., 1986). Compliance was rated on a 6-point scale: 0—client did not attempt assigned homework; 1—client attempted homework, but was unable to execute it; 2—client did a small portion of the homework; 3—client completed some, but not all homework; 4—client completed assigned homework; and 5—client did more homework than assigned.

**Homework Completion- Participant.** Participants completed the Homework Rating Scale II (HRS-II; Kazantzis et al., 2004) from treatment weeks 2 through 6. Participants rated 12 items related to their engagement in assigned activities (e.g., quantity, quality, mastery, difficulty, comprehension, pleasure) on a 0 (not at all) to 4 (completely) scale. We compared treatment arms on the average completion score across weeks 2 through 6.

**Treatment Adherence.** Five independent evaluators rated treatment adherence across 20% of sessions, distributed across treatment arm, session number, and therapist along 6 dimensions: (1) *Therapy elements* – a checklist of treatment manual content for each session was rated as follows: 0 = Did not present materials; 1 = Incomplete presentation materials; 2 = Presented all materials; 3 = Unable to rate. We computed the mean percent adherence to the planned treatment content across rated sessions (i.e., proportion of scores = 2; M=95%, SD=5%; AMP: M=92%, SD=4%; SMT: M=98%, SD=4%). (2) *Therapy adequacy* – adequacy of the therapist’s presentation of therapy elements: 1 = Poor, 2 = Mediocre, 3 = Satisfactory, 4 = Good, 5 = Excellent. The mean adequacy of the therapist’s presentation of therapy elements across sessions was computed (M=4.78, SD=0.53; AMP: M=4.70, SD=0.61; SMT: M=4.88, SD=0.38). (3) *Therapy adherence* – therapist implemented interventions not included in the treatment manual. 0 = Did not implement other interventions; 1 = Some implementation of other interventions; 2 = Complete implementation of other interventions; 3 = Unable to rate. We computed the mean percent of non-adherence across sessions such that higher scores reflect greater proportion of non-adherence (0% = fully adherent; i.e., never implemented other treatment strategies; M=3%, SD=16%; AMP: M =0%, SD=0%; SMT: M=6%, SD=24%). (4) *Therapist factors* – comprised four items reflecting non-specific psychotherapy skill implementation (i.e., engaged in interactive exchange with participant; exhibited non-judgment/supportive/empathetic behavior toward participant; provided coherent explanations; conducted well-constructed session). 0 = Did not implement factors; 1 = Some implementation of factors; 2 = Full implementation of factors; 3 = Unable to rate. We computed the mean percent adherence to non-specific psychotherapy skills across sessions such that higher scores reflect greater adherence (M=96%, SD=3%; AMP: M =95%, SD=2%; SMT: M=98%, SD=3%). (5) *Therapist adequacy* –adequacy of the therapist’s demonstration of non-specific psychotherapy skills. 1 = Poor, 2 = Mediocre, 3 = Satisfactory, 4 = Good, 5 = Excellent. The mean adequacy of non-specific psychotherapy skill demonstration was computed across sessions (M=4.73, SD=0.68; AMP: M =4.82, SD=0.39 ; SMT: M=4.61, SD=0.92). (6) *Participant factors* – how difficult do you think it was to work with this participant? 1 = Not difficult, 2 = Somewhat Difficult, 3 = Moderately Difficult, 4 = Very Difficult, 5 = Extremely Difficult. We computed the mean across sessions of the perceived difficulty working with participants (M=1.19, SD=0.48; AMP: M =1.09, SD=0.29; SMT: M=1.31, SD=0.62).

**Analysis of Primary Outcome**

***fMRI Acquisition and Analysis***

Participants were scanned in a 3T General Electric 750 scanner using an 8-channel head array coil. The SID task was administered over two runs. Each scanning session included a three-plane scout scan, a sagittally acquired spoiled gradient recalled (SPGR) sequence for acquiring T1-weighted images (172 slices; thickness= 1mm; TI=450ms, TR=8ms, TE=3ms; matrix size= 192X256; FOV=256 cm; flip angle=12ﹾ; sagittal plane) and T2*-weighted axially acquired echo-planar imaging (EPI) scans to measure blood oxygen level dependent (BOLD) signals (slice thickness=3mm; slice spacing=1mm; TR=1.5s, TE=32ms; matrix size=64 x 64, FOV=240mm; flip angle=80ﹾ).

***Image Preprocessing and Individual Level Analysis***

Preprocessing and individual level analyses were conducted using Analysis of Functional Images (AFNI; <https://afni.nimh.nih.gov/afni>) (Cox, 1996). Standard preprocessing steps were used with the afni.proc.py tool, including removal of outlying acquisitions, despiking, slice time correction, functional image realignment, co-registration of anatomical and functional scans, spatial smoothing of 6mm, and non-linear spatial standardization to MNI space. For each subject, preprocessed time series data were analyzed using a multiple regression model containing motion and task response regressors. Trials were coded on three levels of incentive magnitude (none, low, high), two incentive types (reward, punishment), and two phases (anticipation, outcome) regressors. Regressors of no interest included motion parameters and the rating phase. Regressors were shifted by a gammavariate hemodynamic response function (AFNI:waver) and individual preprocessed EPI data were entered into a general linear model.

Following group-level analyses, permutation testing to protect against false positive clusters was conducted using AFNI’s 3dClustSim with the mixed-model spatial autocorrelation function (-acf) and the NN1 bisided option (voxel-wise *a priori* probability of .005 with corrected cluster-wise activation probability of 0.05). This resulted in a threshold corrected cluster of *k*=4 contiguous voxels. We then extracted parameter estimates from significant clusters in the Group by Time analysis using AFNI’s 3dROIstats to visualize findings.

Prior to group-level analyses and blind to treatment assignment, a quality assessment of behavioral and fMRI data were conducted for each participant. Data from n=6 participants was removed at baseline (pre-treatment): 2 participants did not complete both runs of the SID (i.e., 50% missing data); 1 participant did not complete the portion of the scan necessary to orient functional data to scanner specificities; 3 participants displayed excessive motion resulting in poor alignment between structural and functional images and poor fMRI signal-to-noise. Data from n=3 participants was removed at post-treatment: 3 participants displayed excessive motion resulting in poor alignment between structural and functional images and poor fMRI signal-to-noise. Note that one participant was removed at baseline and at post, such that there was a total of 8 separate participants whose data were removed across either timepoint.

***Group Level Sensitivity Analysis: 3dGLMM***

Given the primary linear mixed effects analysis suggested notable baseline differences in striatal activation between AMP and SMT, we conducted a follow-up sensitivity analysis using AFNI’s 3dGLMM to account for the possibility of overly influential datapoints without removing them (extreme values modeled via the Student’s t-distribution). Change in voxel-wise activation in the striatum during social reward anticipation trials from pre-to-post treatment was first modeled within each participant; this change was then compared between treatment groups (AMT vs. SMT). Permutation testing to protect against false positive clusters was conducted using AFNI’s 3dClustSim with the mixed-model spatial autocorrelation function (-acf) and the NN1 bisided option (voxel-wise *a priori* probability of .005 with corrected cluster-wise activation probability of 0.05, threshold corrected cluster of *k*=4 voxels).

**Exploratory Analysis of Social Connection Outcomes**

To examine the efficacy of AMP and SMT on social outcomes that were collected weekly throughout treatment (i.e., loneliness, friendship) we conducted linear mixed-effects models (LMM). For measures only collected at pre- and post-treatment (perceived social support, satisfaction with social roles and activities, and satisfaction with participation in discretionary social activities), we conducted separate linear regression models that were fitted for each outcome with pre-to-post treatment change score as the dependent variable and treatment arm (AMP vs. SMT) as the independent variable, covarying for baseline scores, sex at birth, and social connectedness (SCSR). To quantify the magnitude of clinical change, we calculated between-group (AMP vs. SMT) and within group effect sizes using the same approach detailed in the Methods.

***Longitudinal Modeling of the Primary Clinical Outcome (Loneliness and Friendship)***

To test for possible group differences in rates of change over treatment, we fit separate LMMs for loneliness and friendship. The outcome was change from baseline, defined as the post-baseline score minus the baseline score, and only post-baseline observations were included in the models. Fixed effects included treatment arm (AMP vs. SMT), visit, and the treatment-by-visit interaction, adjusting for baseline outcome score, SCSR, and sex at birth. A random intercept and random slope were included for each participant to account for within-subject correlation and individual differences in trajectories. Models were estimated using restricted maximum likelihood (REML), and all available post-baseline observations were used under the assumption that missing outcome data were missing at random. Least-squares means and 95% confidence intervals of change from baseline were estimated for each arm at each post-baseline visit using the emmeans package in R.

**Results**

**Sensitivity Analysis for Primary Neural Target Engagement Outcomes**

There were no significant clusters that emerged from the GLMM between group effects or within group effects for AMP. There were significant within group effects for SMT, resulting in 4 significant clusters in the dorsal striatum. Parameter estimates (reflecting change in activation from pre- to post-treatment) were extracted from the significant clusters (see Supplemental Table 2). All estimates were negative, suggesting that activation in these regions significantly decreased pre-to-post treatment in the SMT group.

**Exploratory Analyses for Social Connection Outcomes**

To explore changes in social connection outcomes, we first quantified the magnitude of change within each treatment group by calculating model-estimated pre- to post-treatment effect sizes (d). Both interventions were associated with robust improvement in loneliness and friendship. Large reductions were observed for loneliness (AMP: d =-2.39; SMT: d=-2.20), and large increases were observed in perceived friendship (AMP: d=1.56; SMT: d=1.75) from pre- to post-treatment. Between-group comparisons (AMP vs. SMT) indicated negligible or small differences in change scores for both loneliness (AMP>SMT: d=-0.19) and friendship (SMT>AMP: d=0.20). Effect sizes are provided in Supplemental Table 3. LMMs revealed no significant group differences in changes over treatment for loneliness and friendship at any timepoint (all *p*>.05), indicating the rates of change did not differ between the AMP and SMT groups, though effect sizes demonstrate large improvements in loneliness and friendship in both groups over treatment. Similarly, there were no significant group differences in final post-treatment outcomes for these variables.

Within-group effect sizes for other exploratory social connectedness measures indicated moderate to large improvements. Large increases were observed in AMP participants for satisfaction with social roles (d=1.08) and satisfaction with discretionary social activities (d=1.03), while SMT participants showed moderate increases in these domains (d=0.76 and 0.60, respectively). There were small-to-medium improvements in AMP on perceived social support (d=0.41), but limited improvement in the SMT group (d=0.28), and small between-group differences (AMP>SMT: d=0.13).

After adjusting for baseline scores, group differences in change over treatment between AMP and SMT were significant for satisfaction with discretionary social activities (d=0.43) but non-significant for satisfaction with social roles, despite small between-group effect sizes favoring improvements in the AMP group (d=0.32). See Supplementary Tables 3-5.

**Supplemental Table 1**.

*Session content for Amplification of Positivity and Stress Management Training.*

| **Session #** | **AMP** | **SMT** |
| --- | --- | --- |
| **1** | Psychoeducation on positive emotions; noticing and amplifying positive events | Psychoeducation on stress; progressive muscle relaxation |
| **2** | Gratitude: Counting blessings | Organization Skills: Personal Organization |
| **3** | Prosocial Acts: Acts of Kindness | Organization Skills: Procrastination |
| **4** | Pleasurable & Meaningful Activities | Organization Skills: Time Management |
| **5** | Integrating skills: Creating personalized positive social activity plan | Integrating skills: Applied relaxation and organization skills |
| **6** | Review of gains, relapse prevention, and future planning | |

*Note*. AMP= Amplification of Positivity. SMT= Stress Management Training.

**Supplemental Table 2**

*Regions of interest analysis showing significant within group effects pre-to-post treatment for the SMT arm during social reward anticipation.*

| Region | Cluster size  (# voxels) | MNI Coordinates  Center of Mass  (*x y z*) | | | *t*-statistic |
| --- | --- | --- | --- | --- | --- |
| Left caudate | 26 | -13 | 6 | 8 | -3.10 |
| Right caudate | 19 | 14 | 1 | 15 | -3.09 |
| Left putamen | 7 | -18 | 3 | -11 | -3.27 |
| Left putamen | 6 | -27 | 13 | 6 | -3.03 |

*Note.* MNI = Montreal Neurological Institute. Results from the GLMM analysis indicate a significant within group effect pre-to-post treatment for the SMT arm on percent signal change during social reward anticipation (low and high reward) trials of the Social Incentive Delay Task. Activation decreased pre-to-post treatment in the SMT arm in the above clusters. There were no within group effects for the AMP arm. See Supplemental Figure 3 for visualization.

**Supplemental Table 3**

*Within-Group Effect Sizes (Cohen’s d) Pre- to Post-Treatment*

| **Outcome** | **AMP** | **SMT** |
| --- | --- | --- |
| **Loneliness** (NIH Toolbox) | -2.39 | -2.20 |
| **Friendship** (NIH Toolbox) | 1.56 | 1.75 |
| **Social Roles and Activities Satisfaction** (PROMIS) | 1.08 | 0.76 |
| **Discretionary Social Activities Satisfaction** (PROMIS) | 1.03 | 0.60 |
| **Perceived Social Support** (NIH Toolbox) | 0.41 | 0.28 |

*Note.* AMP = Amplification of Positivity; SMT = Stress Management Training. Treatment response magnitudes were quantified by computing within-group effect sizes (Cohen’s *d*).

**Supplemental Table 4**

*Descriptive statistics for NIH Toolbox Friendship and Loneliness measures by treatment group throughout treatment.*

|  |  | **AMP** | | | **SMT** | | |
| --- | --- | --- | --- | --- | --- | --- | --- |
| **Measure** | **Timepoint** | ***N*** | ***M*** | ***SD*** | ***N*** | ***M*** | ***SD*** |
| **Friendship** | Baseline | 54 | 21.81 | 6.85 | 52 | 21.71 | 6.44 |
|  | Week 1 | 54 | 22.28 | 7.29 | 52 | 22.77 | 6.57 |
|  | Week 2 | 53 | 23.06 | 7.09 | 48 | 23.10 | 6.70 |
|  | Week 3 | 49 | 23.18 | 7.34 | 47 | 23.85 | 6.76 |
|  | Week 4 | 47 | 23.94 | 7.58 | 45 | 24.02 | 6.48 |
|  | Week 5 | 45 | 24.47 | 7.97 | 44 | 25.20 | 7.39 |
|  | Week 6 | 45 | 24.82 | 8.25 | 43 | 25.28 | 6.53 |
|  | Post-treatment | 43 | 25.30 | 8.31 | 45 | 25.56 | 7.05 |
| **Loneliness** | Baseline | 54 | 16.87 | 3.83 | 52 | 17.19 | 3.64 |
|  | Week 1 | 54 | 15.85 | 4.08 | 52 | 16.02 | 3.63 |
|  | Week 2 | 53 | 15.42 | 3.73 | 48 | 15.60 | 3.85 |
|  | Week 3 | 49 | 14.53 | 4.34 | 47 | 15.00 | 3.71 |
|  | Week 4 | 47 | 14.83 | 4.51 | 45 | 14.38 | 3.49 |
|  | Week 5 | 45 | 13.78 | 4.33 | 44 | 14.07 | 3.81 |
|  | Week 6 | 45 | 13.16 | 4.88 | 43 | 13.40 | 4.15 |
|  | Post-treatment | 43 | 12.42 | 4.70 | 45 | 13.11 | 4.65 |

*Note.* N = sample size; M = mean; SD = standard deviation; Post-tx = post-treatment. AMP = Amplification of Positivity; SMT = Stress Management Training.

**Supplemental Table 5**

*Descriptive summaries of social connectedness outcomes at baseline and post-assessment for AMP (n=43) and SMT (n=45) treatment arms.*

| Measure |  | Baseline *M(SD)* | Post-Assessment *M(SD)* | Change *M(SD)* | Difference in Change  (AMP-SMT) | 95% CI | *p* | d_within_  95% CI | d_between_  95% CI |
| --- | --- | --- | --- | --- | --- | --- | --- | --- | --- |
| Perceived Social Support | |  |  |  | 0.82 | [-1.85, 3.48] | 0.545 |  | 0.13  [-0.30, 0.56] |
|  | AMP | 26.72 (7.64) | 29.60 (6.82) | 2.88 (8.01) |  |  |  | 0.41  [0.09, 0.73] |  |
|  | SMT | 28.69 (7.19) | 29.96 (8.64) | 1.27 (5.81) |  |  |  | 0.28  [-0.03, 0.60] |  |
| Satisfaction with Social Roles and Activities | |  |  |  | 2.11 | [-0.71, 4.93] | 0.141 |  | 0.32  [-0.11, 0.75] |
|  | AMP | 18.24 (6.19) | 25.12 (7.68) | 6.87 (7.59) |  |  |  | 1.08  [0.76, 1.40] |  |
|  | SMT | 20.22 (5.70) | 24.27 (8.15) | 4.04 (6.63) |  |  |  | 0.76  [0.44, 1.07] |  |
| Satisfaction with Discretionary Social Activities | |  |  |  | 2.69 | [0.03, 5.35] | 0.048 |  | 0.43  [0.01, 0.86] |
|  | AMP | 15.19 (5.52) | 21.56 (6.74) | 6.37 (7.04) |  |  |  | 1.03  [0.71, 1.34] |  |
|  | SMT | 15.84 (5.09) | 19.31 (7.36) | 3.47 (6.11) |  |  |  | 0.60  [0.28, 0.91] |  |

*Note.* AMP = Amplification of Positivity. SMT = Stress Management Training. Change reflects the difference from baseline (post-treatment minus pre-treatment). Effect sizes (Cohen’s *d*) were quantified by computing within- and between-group effect sizes (AMP > SMT).

**Supplemental Figure 1**

*Experimental paradigm for the Social Incentive Delay (SID) task, modified after Spreckelmeyer et al. (2009).*

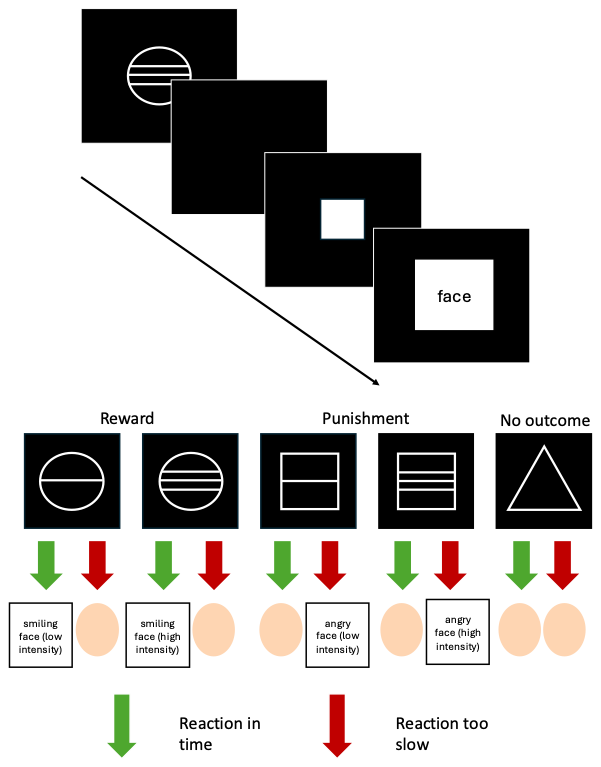

*Note.* In accordance with medRxiv policies regarding the inclusion of photographs of people, facial stimuli in this figure could not be displayed in the preprint. Please contact the corresponding author to request access to the original figure.

**Supplemental Figure 2**

*Diagram of* *study procedures.*

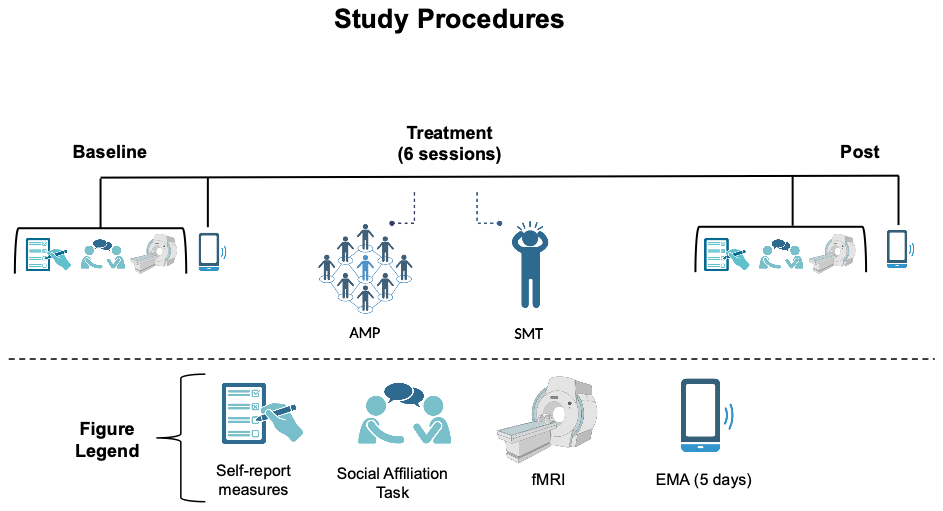

*Note.* AMP = Amplification of Positivity; SMT = Stress Management Training. EMA = Ecological Momentary Assessment. fMRI = functional magnetic resonance imaging. In the first part of the baseline visit, participants completed self-report measures and the social affiliation task. Immediately following the first part of the baseline visit, participants completed EMA 4 times a day for 5 days. Participants then completed the fMRI in the second part of the baseline visit. Participants repeated these study procedures following treatment, however at post participants completed the fMRI in first part of the post visit, then 5 days of EMA. Following completion of EMA, participants completed the self-report measures and social affiliation during the second part of the post visit.

**Supplemental Figure 3.**

*Results from the GLMM sensitivity analysis for the SMT group.* *Striatal activation pre-treatment to post-treatment during anticipation of social reward decreased in the SMT group and did not change in the AMP group.*

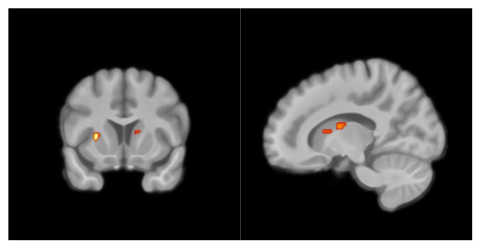
